# Reliability and responsiveness of digital mobility outcomes derived from remote augmented-reality rehabilitation in Parkinson’s disease

**DOI:** 10.64898/2026.12.21.26371182

**Authors:** Pieter van Doorn, Eva Hoogendoorn, Annejet van Dam, Kenneth Meijer, Melvyn Roerdink

## Abstract

Mobility in people with Parkinson’s disease is usually assessed with clinical tests. Augmented-reality (AR) glasses used for rehabilitation capture head pose, from which digital mobility outcomes (DMOs) can be validly derived. However, their reliability and longitudinal interpretability remain unclear. This study investigated the reliability, minimal detectable change (MDC), and longitudinal changes of AR-derived DMOs during routine rehabilitation.

Data from 78 people with Parkinson’s disease who completed a 6-week home-based AR rehabilitation program were analysed. DMOs representing squatting, transfers, pivot turning, and straight walking were derived from AR recordings. Within-participant reliability was assessed between blocks of one to three averaged exercise recordings using intraclass correlation coefficients (ICC), and MDC was determined for each DMO. Group-level and individual changes were evaluated using repeated-measures ANOVA and MDC, respectively.

Reliability ranged from moderate to excellent (ICC = 0.607–0.993) without bias and improved when averaging two consecutive exercise recordings (ICC = 0.780–0.994), with no consistent benefit from a third recording. At group level, squat and stand-to-sit durations decreased (3.04 to 2.54 s, and 2.96 to 2.77 s resp.), and step length (0.51 to 0.53 m) and maximum gait speed (1.06 to 1.12 m/s) increased. Individual responses for these DMOs were heterogeneous: detectable improvements occurred in 64% of participants for squat duration, 22% for step length, and 30% for maximum gait speed, while detectable declines remained low (9%, 6%, and 11%, respectively). Importantly, MDC-based analyses also identified interpretable individual changes in DMOs without any significant group-level changes.

AR-derived DMOs during routine rehabilitation showed good-to-excellent reliability without bias, with MDC-values providing thresholds for interpreting heterogeneous individual changes coexistent to group-level improvements. AR rehabilitation data thus provide reliable and responsive group-level and individual DMOs, complementing clinical assessments without additional assessment burden, an important step towards personalized digitally-supported rehabilitation.

## Introduction

Parkinson’s disease is a progressive neurological disorder characterized by motor impairments that affect mobility, daily functioning, and quality of life (1). Longitudinal mobility outcomes may provide clinically relevant information on disease progression and treatment response, supporting clinical management in people with Parkinson’s disease (2). However, mobility is typically assessed using brief, supervised clinical tests such as the Timed Up and Go test, Five Times Sit-to-Stand test, and the 10 m walk test (3). These assessments quantify mobility capacity under standardized conditions but provide only episodic measurements and may not capture, or are affected by, the typical day-to-day variability in motor performance in people with Parkinson’s disease or changes occurring outside the clinical assessment setting (4).

Real-world, continuous digital measures of mobility (digital mobility outcomes or DMOs) offer an opportunity to complement conventional clinical assessments. DMOs provide objective, quantitative measures of mobility, such as walking speed, that can be collected repeatedly during everyday activities (5, 6). Recent studies have shown that DMOs can capture day-to-day variability and subtle changes in motor symptoms that may be missed by episodic clinical assessments (7, 8). Furthermore, patients with Parkinson’s disease and healthcare professionals have expressed interest in personalized monitoring to gain insight into disease progression, treatment effects and individual mobility-related problems (9). Expert consensus also highlights the potential clinical utility of DMOs for supporting personalized clinical decision-making in people with Parkinson’s disease (2). Moreover, DMOs may be more sensitive to longitudinal changes than corresponding clinical measures in people with early Parkinson’s disease (10). Despite growing evidence for the technical feasibility, reliability, and diagnostic sensitivity of DMOs, their utility for repeated longitudinal assessment in real-world settings remains less well established (11).

Augmented reality (AR) rehabilitation technologies provide a promising approach for collecting DMOs because the same wearable device used to deliver rehabilitation exercises can simultaneously capture movement data from which DMOs may be derived. AR glasses can continuously record three-dimensional position and orientation of the wearer’s head, hands, and point of gaze, from which DMOs can be derived. This enables mobility to be quantified during the rehabilitation exercise itself, without requiring a separate assessment task or an additional measurement device. Integrating measurement with rehabilitation may therefore reduce assessment burden while enabling repeated collection of DMOs across rehabilitation exercises. Such an approach could extend digital mobility assessment beyond dedicated clinical tests and provide longitudinal information on gains or declines in mobility performance during routine rehabilitation or provide insight into the effect of rehabilitation treatments such as dose-response relationships.

We previously developed and validated an automated framework for extracting mobility measures from AR glasses recordings collected during AR rehabilitation exercises. The framework automatically identifies distinct mobility activities, including straight walking, pivot turning, squatting, and sit-to-stand and stand-to-sit transfers, and derives lab-validated DMOs (i.e., gait speed, step length, cadence, turn duration, squat duration, squat depth, and transfer duration) (12). However, whether these DMOs are sufficiently reliable longitudinally remains unclear. Quantifying within-participant variability and establishing the minimal detectable change are necessary to distinguish genuine changes in mobility from measurement error or day-to-day variability and would allow for interpretations on individual changes over time.

The objective of this study is to determine the reliability and responsiveness to change of AR-derived DMOs during rehabilitation in people with Parkinson’s disease, using a longitudinal dataset collected in the study of Hoogendoorn et al. (2026) in which 100 people with Parkinson’s disease trained 6 weeks with Strolll’s AR neurorehabilitation platform at home (5 times per week, sessions of 30 active minutes by default) (13). We aimed to: (1) quantify the within-participant reliability of AR-derived DMOs and determine the number of repetitions in DMO-specific rehabilitation exercises required to obtain reliable estimates; (2) establish the minimal detectable change at the 95% confidence level (MDC) for interpreting individual changes in AR-derived DMOs; and (3) characterize longitudinal group-level and individual changes in AR-derived DMOs over a six-week period of AR rehabilitation at home. Together, these analyses evaluate whether AR-derived DMOs collected during routine rehabilitation of people with Parkinson’s disease provide sufficiently reliable and interpretable DMOs for characterizing longitudinal individual and group changes in mobility.

## 1 Materials and Methods

### 1.1 Study population and dataset

Participants from the trial reported by Hoogendoorn et al. (2026) who completed the 6-week home-based AR rehabilitation program were included in the present study. In total, 78 participants met this criterion (13). Participant characteristics are summarized in Table 1.

**Table 1.** Participant characteristics.

| **Characteristic** | **N=78** |
|---|---|
| Age (years) | 69.4 ± 8.0 [46-87] |
| Gender (M/F) | 54/24 |
| Time since diagnosis (years) | 5.2 ± 4.6 [0-24] |
| H&Y (1/2/3) | 19/43/16 |
| LEDD (max mg/day) | 560.8 ± 341.0 [0-1480] |
| MoCA score | 24.8 ± 3.4 [13-30] |
| History of falls (past year) | 0.9 ± 1.2 [0-6] |
| Freezers (yes/no)* | 29/49 |
| MDS-UPDRS part III | 24.8 ± 10.1 [3-56] |
| PASE | 133.0 ± 77.3 [0-364] |

Values are presented as mean ± SD [range] if not described differently. LEDD = levodopa equivalent daily dose, H&Y = Hoehn and Yahr Scale, MoCA = Montreal Cognitive Assessment, MDS-UPDRS = MDS-Unified Parkinson's Disease Rating Scale, PASE = Physical Activity Scale for the Elderly.
\*Freezing is defined as a nonzero score on the New Freezing of Gait Questionnaire.

The original trial was approved by the Medical Ethics Committee United, the Netherlands (R24.008, NL-005736). Participants signed their individual informed consent prior to participating in the trial, in accordance with the Declaration of Helsinki. The present study involved a retrospective analysis of data collected during this trial. The data were accessed for research purposes on 16-09-2025. The dataset was pseudonymised, and the authors did not have access to information that could directly identify individual participants.

Augmented-reality rehabilitation exercises were performed on the Strolll AR neurorehabilitation platform (Strolll Ltd, Stafford, UK), running on HoloLens 2 or Magic Leap 2 AR glasses. Both devices use camera- and inertial-sensor-based inside-out tracking to estimate the six-degree-of-freedom pose of the glasses, consistent with visual-inertial SLAM approaches commonly used in AR systems (14). In a recent capability-based taxonomy of smart glasses, both devices were classified as Tier 1 (persistent spatial AR), the highest level of spatial-tracking capability, characterised by native positional tracking, environment mapping, and cross-session anchor recovery (15). During these exercises, the glasses recorded their 3D position and 3D orientation with regard to their surroundings, with an average sampling rate of approximately 60Hz. Configuration settings, including difficulty level and duration of the rehabilitation exercises, were recorded alongside exercise-specific event data, which can be found in Supplementary Table S1.

The gamified AR rehabilitation exercises included in this analysis were *Smash*, *Mole Patrolll*, *Basketball*, and *Wobbly Waiter*. Each exercise corresponded to one of the four mobility domains investigated, that is, pivot turning, straight walking, squatting, and transfers, respectively. Examples of each exercise are provided in Supplementary Video S1 and further described in Supplementary Table S1. The 6-week at home rehabilitation program comprised of multiple sessions a week (default 5), each comprising multiple of these exercises. Throughout this study, the term *session* refers strictly to a block of exercises performed on a single day while an exercise recording refers to an individual recording of a gamified rehabilitation exercise (i.e., *Smash, Mole Patrolll, Basketball, Wobbly Waiter*).

For this study, data collected during the 6-week at home intervention period were considered. For each participant, the completed exercises were divided into six consecutive exposure periods of approximately equal number of rehabilitation exercise recordings, representing increasing cumulative exposure to the intervention. Participants were excluded from further analysis if fewer than two eligible exercise recordings were available in any of the six exposure periods.

### 1.2 Data (pre-)processing

Strolll Ltd was not involved in data processing or algorithm development in this study. All data was resampled to a uniform sample rate of 60Hz. Recordings with an original sample frequency below 30 Hz were excluded (<3% for each exercise), which may be caused by occasional loss of tracking (1.7% of all exercises). Event timestamps originating from the application (e.g., start and stop events) were mapped onto the resampled time base by first identifying the nearest corresponding sample in the original recording and subsequently locating the nearest sample in the resampled signal. Sometimes exercises were intentionally paused, leading to data gaps (2.5% of all exercises). If this occurred at the start or end of the exercise, the exercise recording was trimmed to remove the gap in the data. If there was only one gap within the exercise recording, the data was divided to retain two sections of the data (2.2% of all exercise recordings). Exercise recordings containing more than one gap were excluded because the resulting fragmentation could compromise the identification of motor states and derived DMOs (<0.1% of all exercise recordings).

Furthermore, exercise-specific validity criteria were defined for each rehabilitation exercise to ensure that a sufficient amount of data was available for the reliability and responsiveness analyses. A rehabilitation exercise was considered valid when participants performed a minimum number of repetitions within an exercise, that is, ≥5 squats in *Basketball*, ≥5 pivot turns in *Smash*, ≥3 transfers in *Wobbly Waiter*, or ≥5 moles stepped on in *Mole Patrolll* (See Supplementary Table S1).

### 1.3 Data analysis

#### 1.3.1 Motor-state detection and digital mobility outcomes

Motor-state segments and their corresponding DMOs were derived using an adapted version of the framework described previously by van Doorn et al (12). Only DMOs that met the validity criterion established in that study, defined as at least good agreement with a concurrent reference system, were included in the present analysis, as specified in Table 2 (16). These DMOs are research outputs; the commercially available Strolll platform today does not provide them.

**Table 2.** Motor-state detection methods and the derived DMOs.

| **Motor state** | **Detection method from AR device** | **Derived DMOs** |
|---|---|---|
| **Straight walking** | Straight-walking segments were identified based on horizontal head movement and defined as forward movement with limited heading change. Segments with ≥2 m travelled distance and at least three double support phases were retained, detected as minima in band-pass-filtered vertical head position. | Step length; Cadence; Maximum gait speed |
| **Pivot turning** | Head yaw angle was filtered and angular velocity was used to identify candidate turns. Pivot turns had to be performed between the two targets. Curved movements were excluded using trajectory linearity analysis, and valid turns were confirmed based on 180° ± 30° yaw rotation. | Turn duration**;** |
| **Squatting** | Vertical head position was filtered, and game-generated squat events were used to identify and segment individual squat repetitions. Within each event-defined interval (see supplementary Table S1), squats were detected from depth-validated vertical minima, with squat onset and offset determined from changes in vertical velocity. | Squat duration**;** Squat depth |
| **Transfers** | Vertical head position was filtered and classified into sitting and standing states using k-means clustering (k = 2). Transfers were determined from changes in cluster states, with onset and offset refined using vertical velocity and position thresholds. | Sit-to-stand duration; Stand-to-sit duration |

For each DMO, the median value was calculated across all motor-state segments within each exercise and used for subsequent analyses.

#### 1.3.2 Reliability

Within-participant reliability of the extracted DMOs was assessed using two consecutive exercises with constant settings (e.g., difficulty level, duration) within exposure periods 3 or 4. For each participant, eligible exercise recordings were ordered chronologically. Reliability was assessed for increasing numbers of exercise recordings (k = 1–3). For k = 1, reliability was determined by comparing the DMO values from the first and second eligible exercise recording (Figure 1A). For k = 2, the mean DMO value of the first two eligible exercise recordings was compared with the mean of the following two eligible exercise recordings (Figure 1B). For k = 3, the mean of the first three eligible exercise recordings was compared with the mean of the following three eligible exercise recordings (Figure 1C). Thus, each reliability estimate compared two consecutive blocks of exercises containing the same number of eligible exercises, with each block represented by the participant-specific mean DMO value.

**Figure 1.**
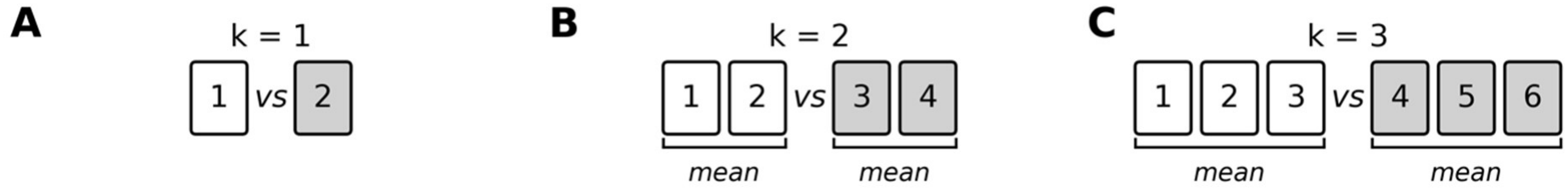
Within-participant reliability evaluation for blocks (white and grey) with increasing numbers k of (averaged) exercise recordings.

Reliability was quantified using intraclass correlation coefficients (ICC) based on a two-way model. Absolute agreement was assessed using ICC_(A,1)_, reflecting both systematic and random differences in absolute performance between blocks (17). ICC-values above 0.50, 0.75, and 0.90 were considered as moderate, good, and excellent agreement, respectively (18). ICC-values for absolute agreement were substantiated with bias and limit of agreement measures, as calculated using a Bland-Altman analysis (19). These biases were evaluated using paired-sample t-test. Significance was set at 0.05.

Measurement error was quantified using the standard error of measurement (SEM) and the minimal detectable change at the 95% confidence level (MDC). The SEM was calculated from the standard deviation of the paired block-level difference scores (20):

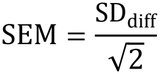

where SD_diff_ represents the standard deviation of the participant-level difference scores between Block 1 and Block 2. The MDC was calculated as:

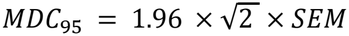

where 1.96 represents the 95% confidence coefficient. MDC values were also expressed as percentages of the corresponding mean DMO value.

The reliability analysis was performed separately for each extracted DMO (Table 2) and for each number of (averaged) consecutive exercise recordings (k = 1–3, Figure 1). Changes in reliability and measurement error associated with averaging multiple consecutive exercise recordings (k=2 or 3) were evaluated relative to the single exercise recording (k = 1). For subsequent MDC-based analyses, we chose the smallest number of (averaged) consecutive exercises for which all DMOs demonstrated at least good absolute-agreement reliability (ICC_(A,1)_ ≥ 0.75). This criterion was used to achieve adequate measurement reliability while minimizing the number of exercises required for a obtaining reliable DMOs.

#### 1.3.3 Longitudinal group and individual changes

To evaluate changes in movement performance over time, DMOs were aggregated within the six predefined exposure periods. For each participant and each exposure period, the mean value of the extracted DMO was calculated across all eligible exercise recordings.

To evaluate whether DMOs changed across the six exposure periods on a group level, a repeated-measures analysis of variance (RM-ANOVA) was performed with exposure period as the within-subject factor (6 levels). When the assumption of sphericity was violated, Greenhouse–Geisser correction was applied. To identify which exposure periods differed, planned reverse Helmert contrasts were performed, comparing each exposure period with the mean of all previous periods (e.g., period 6 vs. the mean of periods 1–5), with Holm correction for multiple comparisons. Effect sizes for these contrasts were reported as paired Cohen’s *d*.

Individual changes in movement performance were evaluated using the MDC. For each participant, changes in each DMO were calculated for each subsequent exposure period relative to the first exposure period (Period 1). At each exposure period, detectable longitudinal change was assessed cumulatively, such that all changes observed from Period 2 up to and including the current period were considered. A change exceeding the MDC in the direction of improvement was classified as a detectable improvement, whereas a change exceeding the MDC in the opposite direction was classified as a detectable decline. Changes within the MDC were considered indistinguishable from measurement error or day-to-day variability.

## 2 Results

### 2.1 Inclusion

Of the 78 enrolled participants, 55 met the inclusion criteria for squatting, 42 for transfers, 56 for left pivot turns, 44 for right pivot turns, and 63 for straight walking. Participants were excluded primarily because they did not complete a sufficient number of exercises, or the minimal number of repetitions/segments within a valid exercise recording, to meet the predefined inclusion criteria.

Across the included participants, 57,593 squats, 13,022 transfers, 34,052 left pivot turns, 28,297 right pivot turns, and 29,001 straight walking segments were available for analysis. The participant flow and reasons for exclusion are presented in Figure 2.

**Figure 2.**
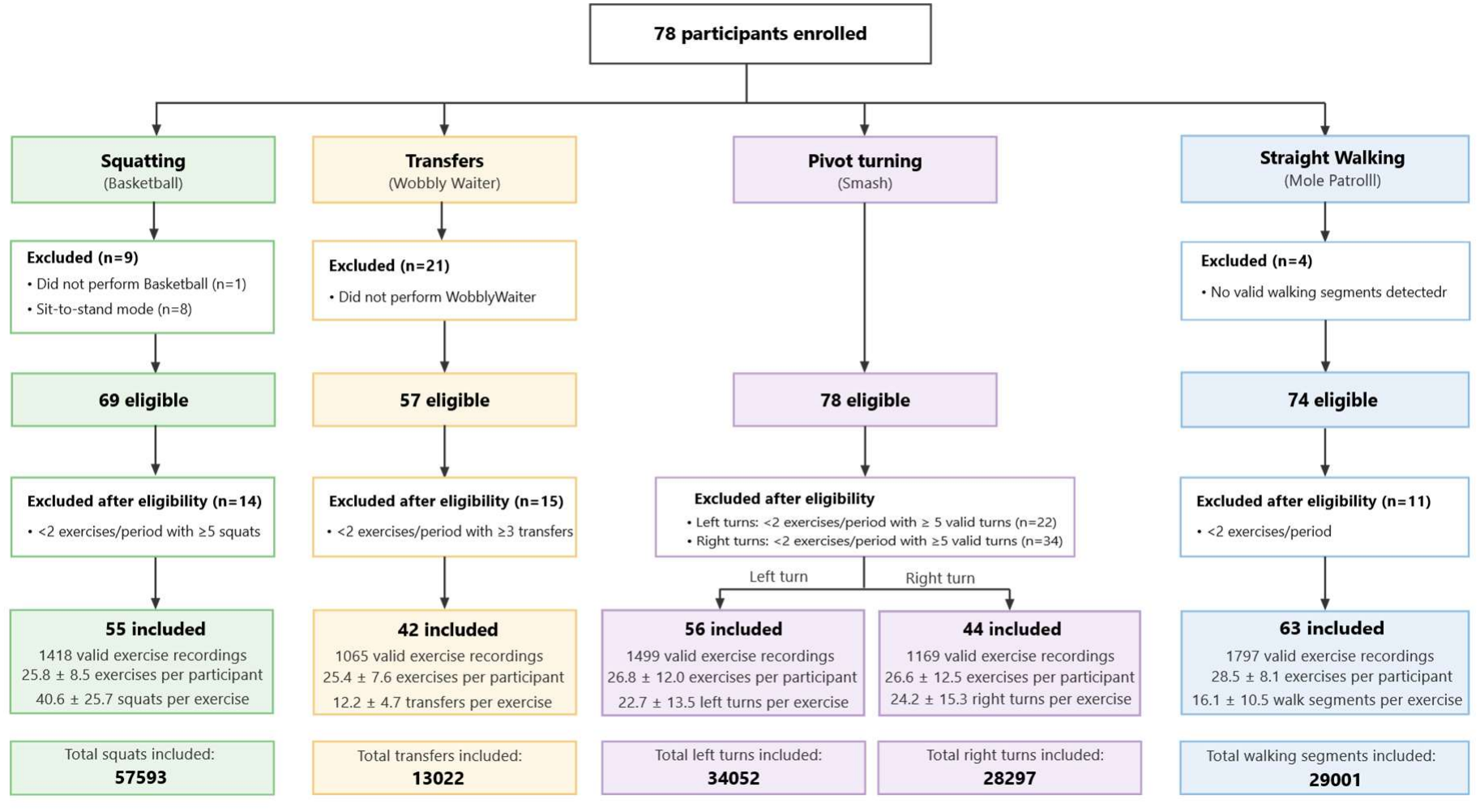
flowchart of inclusion of the number of squats, transfers, turns, and walking segments from which DMOs will be derived for the subsequent reliability and responsiveness analyses

### 2.2 Reliability

Reliability of the derived DMOs ranged from moderate to excellent across the averaging conditions (ICC(A,1) = 0.607–0.998; Table 3). For single exercise recording (k = 1), reliability was moderate-to-excellent, with ICC(A,1)-values ranging from 0.607 for cadence to 0.993 for squat depth. Reliability generally increased when DMOs were averaged over consecutive exercise recordings, with the largest improvements observed when increasing from k = 1 to k = 2 (Table 3). Across DMOs, ICC(A,1)-values ranged from 0.780–0.994 for k = 2 and from 0.706–0.998 for k = 3. Averaging DMOs over two consecutive exercise recordings increased reliability for all-but-one DMO (Table 3). Further averaging over three consecutive exercise recordings resulted in smaller and less consistent changes in reliability (Table 3). Note that the number of participants included in the analysis varied with k. This did not affect the core findings, as the reliability estimates remained comparable across averaging conditions when restricting the analysis to participants retained across all conditions (see Supplementary Table S2).

**Table 3.** Reliability, bias, and minimal-detectable change scores for blocks with increasing numbers k of (averaged) exercise recordings.

| **Movement & DMO** | **k (N)** | **Mean ± SD (Block 1)** | **Mean ± SD (Block 2)** | **Bias (95% LoA)** | **ICC<sub>(A,1)</sub>** | **MDC (%)** |
|---|---|---|---|---|---|---|
| **Squatting** |  |  |  |  |  |  |
| Squat duration (s) | 1 (55) | 2.76 ± 0.83 | 2.71 ± 0.82 | -0.04 (-0.88 0.80) | 0.866 | 0.84 (30.7%) |
|  | 2 (53) | 2.69 ± 0.78 | 2.67 ± 0.82 | -0.03 (-0.51 0.45) | 0.953 | 0.48 (17.9%) |
|  | 3 (40) | 2.58 ± 0.73 | 2.55 ± 0.77 | -0.04 (-0.51 0.43) | 0.949 | 0.47 (18.3%) |
| Squat depth (m) | 1 (55) | 0.41 ± 0.18 | 0.41 ± 0.18 | -0.00 (-0.05 0.04) | 0.993 | 0.04 (10.5%) |
|  | 2 (53) | 0.41 ± 0.18 | 0.40 ± 0.18 | -0.00 (-0.04 0.04) | 0.994 | 0.04 (9.8%) |
|  | 3 (40) | 0.40 ± 0.18 | 0.41 ± 0.18 | 0.00 (-0.02 0.03) | 0.998 | 0.02 (6.1%) |
| **Transfers** |  |  |  |  |  |  |
| Sit-to-stand duration (s) | 1 (42) | 1.40 ± 0.33 | 1.44 ± 0.37 | 0.03 (-0.47 0.53) | 0.730 | 0.50 (35.2%) |
|  | 2 (41) | 1.41 ± 0.30 | 1.39 ± 0.34 | -0.02 (-0.44 0.40) | 0.781 | 0.42 (30.0%) |
|  | 3 (34) | 1.40 ± 0.31 | 1.42 ± 0.36 | 0.02 (-0.25 0.30) | 0.911 | 0.28 (19.6%) |
| Stand-to-sit duration (s) | 1 (42) | 2.67 ± 0.80 | 2.79 ± 0.71 | 0.12 (-0.84 1.08) | 0.784 | 0.96 (35.2%) |
|  | 2 (41) | 2.70 ± 0.68 | 2.65 ± 0.60 | -0.05 (-0.89 0.80) | 0.780 | 0.84 (31.4%) |
|  | 3 (34) | 2.63 ± 0.61 | 2.62 ± 0.60 | -0.01 (-0.58 0.55) | 0.891 | 0.56 (21.4%) |
| **Pivot turning** |  |  |  |  |  |  |
| Left turn duration (s) | 1 (56) | 2.29 ± 0.54 | 2.30 ± 0.61 | 0.01 (-0.55 0.57) | 0.878 | 0.56 (24.4%) |
|  | 2 (55) | 2.29 ± 0.56 | 2.31 ± 0.58 | 0.02 (-0.49 0.52) | 0.900 | 0.50 (22.0%) |
|  | 3 (46) | 2.20 ± 0.43 | 2.25 ± 0.51 | 0.04 (-0.37 0.46) | 0.900 | 0.41 (18.5%) |
| Right turn duration (s) | 1 (44) | 2.30 ± 0.46 | 2.32 ± 0.42 | 0.02 (-0.48 0.52) | 0.831 | 0.50 (21.6%) |
|  | 2 (40) | 2.28 ± 0.37 | 2.23 ± 0.37 | -0.05 (-0.45 0.35) | 0.846 | 0.40 (17.6%) |
|  | 3 (36) | 2.23 ± 0.36 | 2.23 ± 0.42 | -0.00 (-0.39 0.39) | 0.874 | 0.39 (17.3%) |
| **Straight walking** |  |  |  |  |  |  |
| Step length (m) | 1 (63) | 0.53 ± 0.10 | 0.54 ± 0.10 | 0.00 (-0.13 0.13) | 0.773 | 0.13 (24.4%) |
|  | 2 (63) | 0.53 ± 0.09 | 0.53 ± 0.10 | -0.01 (-0.09 0.07) | 0.910 | 0.08 (14.4%) |
|  | 3 (59) | 0.53 ± 0.10 | 0.53 ± 0.10 | 0.00 (-0.08 0.09) | 0.898 | 0.09 (16.3%) |
| Cadence (steps/min) | 1 (63) | 111.2 ± 12.6 | 109.4 ± 13.1 | -1.87 (-24.2 20.4) | 0.607 | 22.3 (20.2%) |
|  | 2 (63) | 110.3 ± 11.5 | 111.9 ± 12.1 | 1.61 (-12.8 16.0) | 0.802 | 14.4 (13.0%) |
|  | 3 (59) | 112.0 ± 11.3 | 112.7 ± 12.4 | 0.70 (-17.3 18.7) | 0.706 | 18.0 (16.0%) |
| Max. gait speed (m/s) | 1 (63) | 1.09 ± 0.20 | 1.08 ± 0.21 | -0.00 (-0.18 0.17) | 0.913 | 0.17 (15.9%) |
|  | 2 (63) | 1.09 ± 0.20 | 1.09 ± 0.21 | 0.00 (-0.13 0.13) | 0.947 | 0.13 (12.2%) |
|  | 3 (59) | 1.10 ± 0.21 | 1.11 ± 0.21 | 0.02 (-0.13 0.16) | 0.934 | 0.15 (13.2%) |

For all DMOs, biases (representing systematic differences) between consecutive exercise recordings were not significant. All relative MDC-values decreased with averaging DMOs over two consecutive exercise recordings with values ranging from 9.8–31.4% compared with 10.5–35.2% for single exercise recording. Further averaging to k = 3 did not consistently reduce MDC.

Based on the predefined criterion, averaging DMOs over two consecutive exercise recordings was selected as the configuration for subsequent longitudinal analyses. This was the smallest number of averaged exercise recordings for which all DMOs demonstrated at least good absolute-agreement reliability, with ICC(A,1)-values ranging from 0.780 to 0.994. This configuration also consistently reduced the relative MDC compared with DMOs derived from a single exercise recording, while additional averaging to three exercise recordings provided no consistent further improvement.

### 2.3 Longitudinal changes

#### 2.3.1 Longitudinal changes on a group level

Longitudinal changes varied across DMOs (Table 4, full statistical results, including reverse Helmert contrasts, are provided in Supplementary Table S3). For squatting, squat duration progressively decreased across exposure periods, from 3.04 ± 0.66 s in Period 1 to 2.54 ± 0.87 s in Period 6 (F(2.18, 117.97) = 20.00, p <0.001). All five reverse Helmert contrasts were significant, with Cohen’s d ranging from −0.35 to −0.23. The largest effect was observed for the contrast between Period 2 and Period 1 (d = −0.35). Squat depth did not change systematically over periods.

**Table 4.** Longitudinal changes of DMOs on a group-level across periods.

| **Movement Domain & DMO** | **Period 1 (mean±SD)** | **Period 2 (mean±SD)** | **Period 3 (mean±SD)** | **Period 4 (mean±SD)** | **Period 5 (mean±SD)** | **Period 6 (mean±SD)** | **RM-ANOVA** | **Significant reverse Helmert contrasts** | **Cohen’s d** |
|---|---|---|---|---|---|---|---|---|---|
| **Squatting (N=55)** |  |  |  |  |  |  |  |  |  |
| Squat duration (s) | 3.04±0.66 | 2.76±0.73 | 2.70±0.79 | 2.61±0.84 | 2.53±0.86 | 2.54±0.87 | F(2.18, 117.97)=20.00, p<.001 | P2 vs P1;<br>P3 vs mean(P1-P2);<br>P4 vs mean(P1-P3);<br>P5 vs mean(P1-P4);<br>P6 vs mean(P1-P5) | -0.353;<br>-0.257;<br>-0.284;<br>-0.303;<br>-0.233 |
| Squat depth (m) | 0.41±0.18 | 0.42±0.18 | 0.41±0.18 | 0.41±0.18 | 0.41±0.18 | 0.41±0.18 | F(1.93, 103.96) = 0.31, p = 0.727 |  |  |
| **Transfers (N=42)** |  |  |  |  |  |  |  |  |  |
| Sit-to-stand duration (s) | 1.50±0.34 | 1.45±0.33 | 1.41±0.31 | 1.48±0.35 | 1.45±0.33 | 1.52±0.39 | F(2.64, 108.28) = 3.20, p = 0.032 |  |  |
| Stand-to-sit duration (s) | 2.96±0.82 | 2.86±0.77 | 2.71±0.66 | 2.69±0.58 | 2.66±0.55 | 2.77±0.67 | F(2.76, 113.32) = 4.44, p = 0.007 | P3 vs mean(P1-P2);<br>P4 vs mean(P1-P3) | -0.286;<br>-0.228 |
| **Pivot turning (left N=56; right N=44)** |  |  |  |  |  |  |  |  |  |
| Left turn duration (s) | 2.30±0.53 | 2.31±0.56 | 2.30±0.56 | 2.31±0.59 | 2.29±0.53 | 2.29±0.50 | F(3.37, 185.53) = 0.30, p = 0.850 |  |  |
| Right turn duration (s) | 2.26±0.36 | 2.27±0.40 | 2.30±0.41 | 2.30±0.43 | 2.30±0.45 | 2.32±0.47 | F(2.45, 105.43) = 0.98, p = 0.391 |  |  |
| **Straight walking (N=63)** |  |  |  |  |  |  |  |  |  |
| Step length (m) | 0.51±0.09 | 0.52±0.09 | 0.53±0.09 | 0.53±0.09 | 0.53±0.10 | 0.53±0.09 | F(3.87, 239.84) = 8.51, p = <0.001 | P3 vs mean(P1-P2) | 0.219 |
| Cadence (steps/min) | 111.6±13.3 | 112.5±12.3 | 110.8±11.2 | 113.0±14.3 | 112.2±12.9 | 113.6±12.7 | F(3.27, 202.93) = 1.62, p = 0.182 |  |  |
| Max. gait speed (m/s) | 1.06±0.20 | 1.09±0.20 | 1.09±0.20 | 1.11±0.21 | 1.11±0.22 | 1.12±0.22 | F(3.74, 231.94) = 7.53, p = <0.001 | P2 vs P1;<br>P3 vs mean(P1-P2);<br>P4 vs mean(P1-P3);<br>P5 vs mean(P1-P4);<br>P6 vs mean(P1-P5) | 0.142;<br>0.099;<br>0.153;<br>0.092;<br>0.122 |

For transfers, sit-to-stand duration showed a significant overall effect of exposure period (F(2.64, 108.28) = 3.20, p = 0.032), although none of the reverse Helmert contrasts reached significance. Stand-to-sit duration also changed significantly across exposure periods (F(2.76, 113.32) = 4.44, p = 0.007), decreasing from 2.96 ± 0.82 s in Period 1 to 2.77 ± 0.67 s in Period 6. Significant reverse Helmert contrasts were observed between Period 3 and the mean of Periods 1–2 (d = -0.286), and between Period 4 and the mean of Periods 1–3 (d = -0.228). For pivot turning, neither left nor right turn duration changed significantly across exposure periods.

For straight walking, step length and maximum gait speed showed significant changes across exposure periods, whereas cadence did not (Table 4). Step length increased from 0.51 ± 0.09 m in Period 1 to 0.53 ± 0.09 m in Period 6 (F(3.87, 239.84) = 8.51, p < 0.001). Only one reverse Helmert contrast was significant: Period 3 versus the mean of Periods 1–2 (d = 0.219). Maximum gait speed increased from 1.06 ± 0.20 m/s in Period 1 to 1.12 ± 0.22 m/s in Period 6 (F(3.74, 231.94) = 7.53, p < 0.001), with significant effects across all five reverse Helmert contrasts (Cohen’s d ranging from 0.092 to 0.153).

#### 2.3.2 Longitudinal change on an individual level

Individual trajectories showed substantial heterogeneity (Figure 3 and Figure 4) with cumulative changes in each DMO, based on the MDC, classified as detectable improvements or declines relative to Period 1.

**Figure 3.**
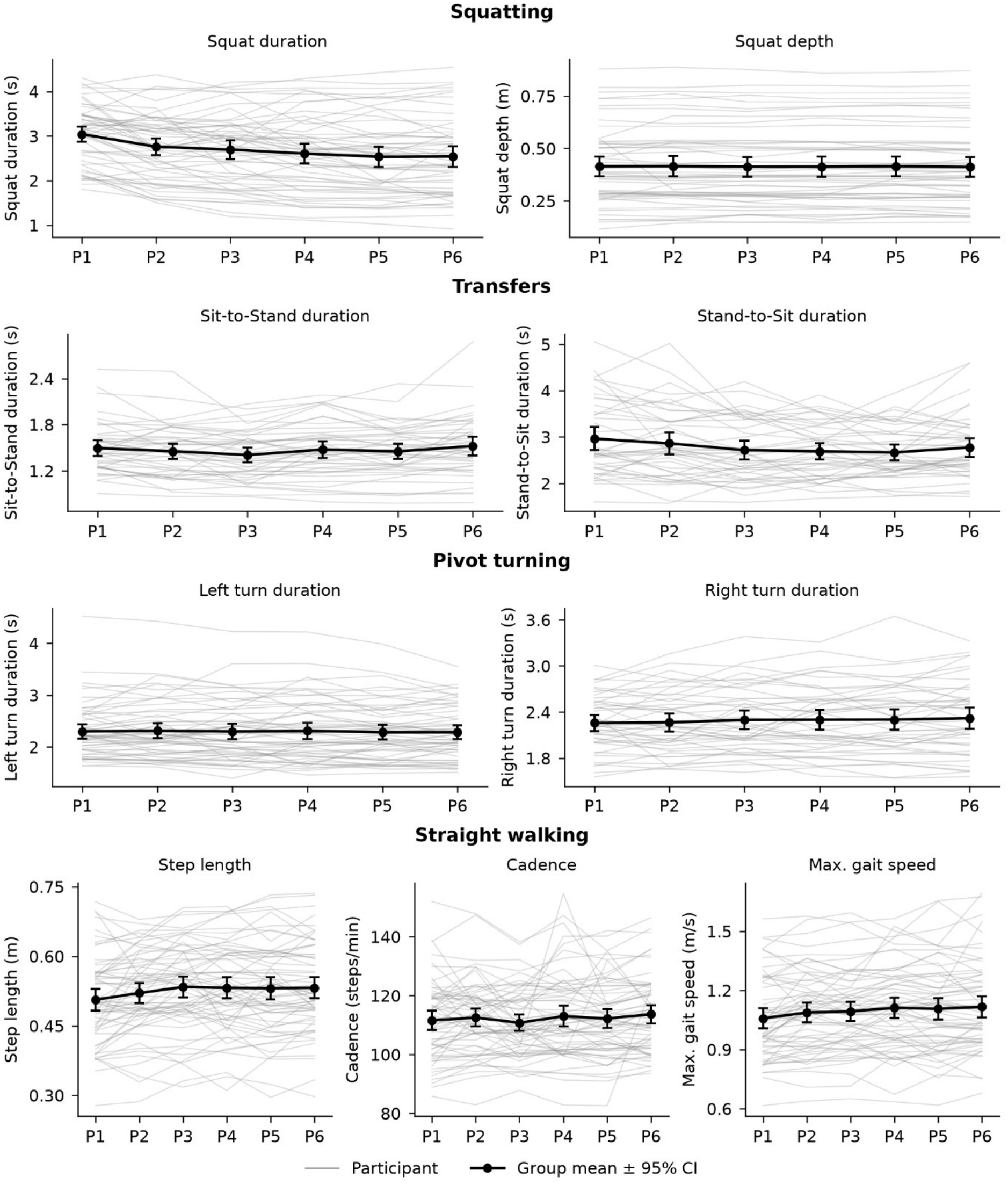
Individual and group-level longitudinal changes in DMOs across the exposure periods (P1-P6).

**Figure 4.**
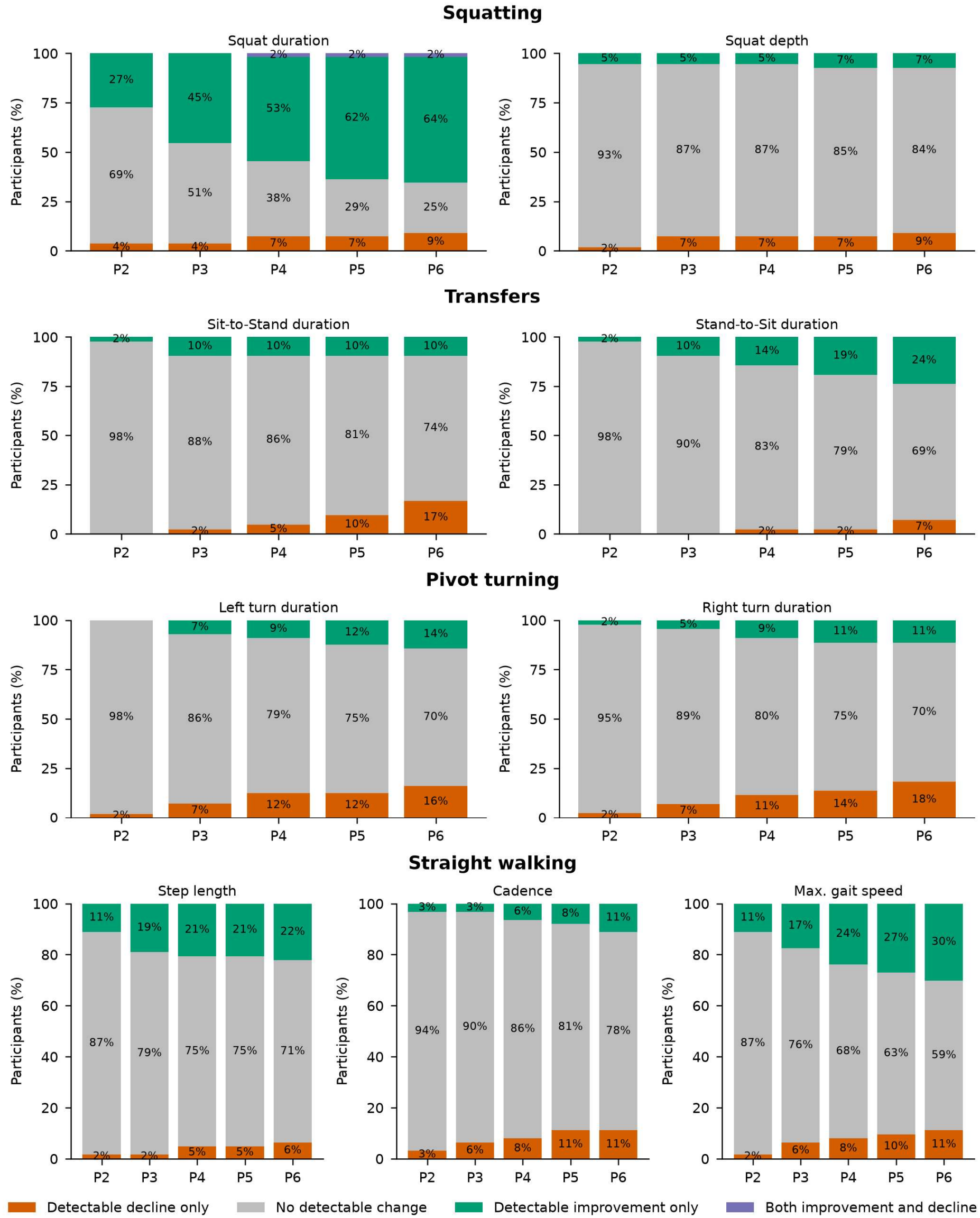
Proportion of participants with detectable individual changes exceeding the MDC, across exposure periods (P2-P6) relative to P1.

**Figure 5.**
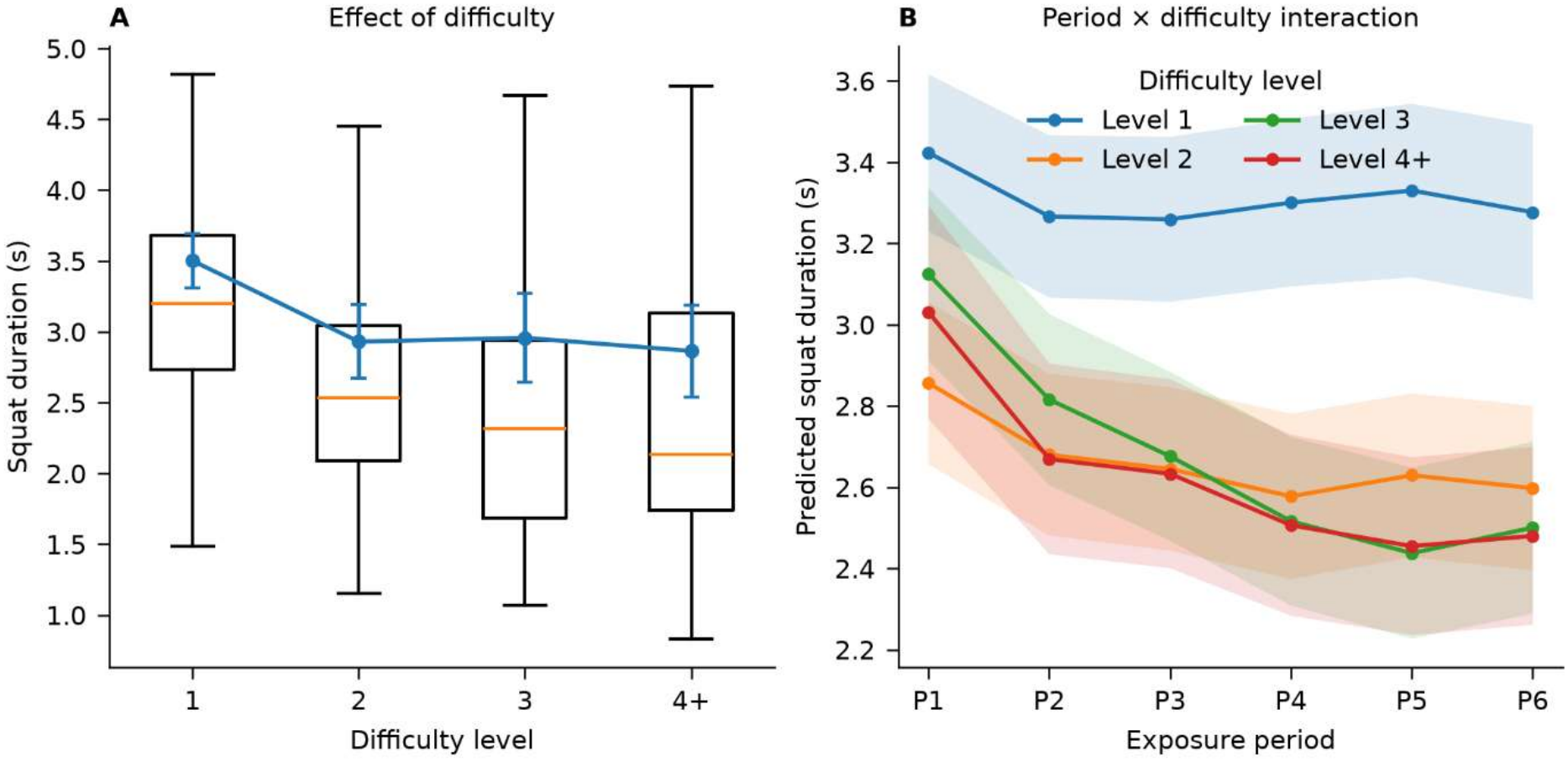
Squat duration across difficulty levels and exposure periods.

For squat duration, detectable improvement predominated and increased across exposure periods, from 27% at Period 2 to 64% at Period 6, while detectable decline remained low (4–9%). For step length, detectable improvement increased from 11% to 22%, while detectable decline remained low (2–6%). For maximum gait speed, detectable improvement increased across exposure periods, from 11% to 30%, while detectable decline remained comparatively low (2–11%) (Figure 4).

For the remaining DMOs, individual responses were more variable. For squat depth, detectable improvements remained relatively stable (5–7%), while detectable declines increased from 2% to 9% (Fig. 4). Similar patterns were observed for sit-to-stand duration, left pivot turning and cadence, with detectable improvements ranging from 2–10%, 0–14% and 3–11%, respectively, and detectable declines ranging from 0–17%, 2–16% and 3–11%, respectively. For stand-to-sit duration, detectable improvement increased from 2% to 24%, while detectable decline remained relatively low (0–7%). For right pivot turning, detectable improvement increased from 2% to 11%, whereas detectable decline increased from 2% to 18% (Fig. 4).

## 3 Discussion

### 3.1 Main results

In this study, we investigated the reliability and responsiveness of DMOs derived from augmented-reality glasses in people with Parkinson’s disease. We assessed their reliability across repeated rehabilitation exercises performed during a 6-week home-based AR rehabilitation program. We established the minimum number of repeated exercises required for reliable DMOs as well as the associated MDC. This allowed us to not only investigate longitudinal changes in these DMOs over the course of the rehabilitation program at a group level, but also at the level of the individuals (i.e., individuals with changes exceeding the MDC).

Overall, our findings support that routinely collected movement data from augmented-reality glasses during rehabilitation exercises allows for deriving DMOs reliably and interpretably regarding responsiveness to change. The investigated DMOs showed moderate-to-excellent reliability, which improved when DMOs were averaged over consecutive rehabilitation exercises. Averaging over two consecutive exercises represented the minimum number of exercises required to achieve at least good absolute-agreement reliability across all DMOs (Table 3). The associated MDC-values (Table 3) provide DMO-specific thresholds for distinguishing individual changes from expected measurement variability (e.g., measurement error or day-to-day variability inherent in people with Parkinson’s disease). Across the six exposure periods, group-level analyses revealed improvements in step length and maximum gait speed, reductions in transfer and squat durations, while squat depth, pivot-turn durations, and cadence did not change systematically over the course of rehabilitation. At the individual level, trajectories were more heterogeneous, with only a subset of participants demonstrating changes exceeding the MDC. Together, these findings indicate that AR-derived DMOs can capture both group-level longitudinal changes as well as individual changes in mobility.

### 3.2 Interpretation and comparison with other literature

#### 3.2.1 Reliability and Minimal Detectable Change (MDC)

MDC-values provide an important reference for interpreting individual changes alongside group-level longitudinal changes, as statistically significant group-level changes do not necessarily indicate that individual changes exceed the expected measurement error or day-to-day variability. This depends on the reliability of the derived DMOs.

Reliability was moderate to excellent for all DMOs (Table 3), but also varied somewhat across DMOs, with the highest reliability observed for squat duration and depth and the lowest for cadence (Table 3). The higher reliability of squatting DMOs may reflect the relatively discrete and constrained nature of the squats within the *Basketball* rehabilitation exercise, leading to more consistent movement execution across repetitions. The other rehabilitation exercises (see also Supplementary video S1) allowed for, or even promoted, greater variability in movement execution, which may explain why the associated ICC-values were lower than those for squatting.

An important finding was that reliability generally improved when DMOs were averaged over consecutive exercises, with the largest improvements observed when increasing from one to two exercise recordings (Table 3). The same was largely true for MDC. This is particularly relevant in the context of remote management of rehabilitation programs, where small differences in task execution, movement strategy, and environmental conditions may introduce noise from a data perspective. Averaging DMOs over consecutive exercises can reduce this variability and provide a more stable estimate of an individual’s DMOs. This aligns with previous research on the temporal aggregation of remote DMOs. Oyama et al. reported that single-sensor DMOs collected during twice-daily unsupervised home assessments were affected by day-to-day fluctuations in motor signs and symptoms, whereas aggregating measurements across multiple days reduced this variability (21). Similarly, the Mobilise-D consortium demonstrated that the required data collection period varied over DMOs (22), while recent work on continuous head-turn kinematics showed that averaging repeated observations improves stability in DMOs (23).

This DMO-specific variability is also evident in the present study, where the magnitude of improvement in ICC and MDC with averaging over repeated exercises differed between DMOs. The largest improvements in reliability were observed for DMOs with lower ICC-values for k=1 (i.e., sit-to-stand duration, stand-to-sit duration, and cadence; Table 3), that is, when DMOs were derived from a single rehabilitation exercise. Further averaging DMOs over three consecutive exercises, however, did not consistently improve reliability. The largest gains in MDC also occurred when increasing the number of (averaged) exercise recordings from one to two, while a third exercise recording provided smaller, DMO-dependent benefits (mainly for transfers, see Table 3). Within the tested configurations, averaging DMOs over two consecutive exercises provides a practical balance between measurement reliability and the number of routine rehabilitation exercises required to obtain a reliable DMO. The so-obtained DMO-specific MDC values provide a basis for interpreting longitudinal changes at the individual level, as will be discussed next.

#### 3.2.2 Longitudinal group changes

Longitudinal changes in DMOs varied across mobility domains (i.e., squatting, transfers, turning, walking), with significant group-level improvements in some DMOs (squat duration, transfer durations, step length, gait speed; Table 4, Figure 3). These findings should be discussed in the context of the specific motor demands and performance incentives of the different rehabilitation exercises.

For example, *Basketball* required repeated sets of squats within a time-limited exercise, rewarding the completion of sets. Although squat depth was visually indicated, deeper squats were not rewarded. Together, this potentially explains the significantly faster squats over periods in the absence of deeper squats. *Mole Patrolll* emphasized walking and stepping, while *Wobbly Waiter* incorporated transfers, walking, and U-turns within a cognitively demanding dual-task context. *Smash* primarily involved upper-limb boxing movements, with pivot turning not being a direct performance target. Such differences in rehabilitation exercises and inherent exercise goals and targets may partly explain why improvements were observed in squat and transfer durations and gait-related DMOs, whereas DMOs associated with pivot turns showed no significant group-level changes.

Another aspect to discuss related to longitudinal changes in DMOs is that of the concurrent change in the difficulty of rehabilitation exercises, considering the progressive nature of the augmented-reality neurorehabilitation intervention (13). For example, squat duration reduced significantly over periods (Fig 3, Table 4) while also the difficulty level setting of the Basketball exercise increased significantly over periods (13). With difficulty level, the required number of consecutive squats increases (i.e., 1 squat for level 1, 3 squats for level 2, …(see Supplementary Table S1)). As squat durations may differ for single and repetitive squatting movements, we need to assess whether the observed longitudinal changes were independent of difficulty level.

To this end, for squat duration an additional linear mixed-effects analyses was performed, with exposure period and difficulty level as categorical fixed effects and participant as a random intercept. We found that squat duration was indeed significantly influenced by both exposure period (χ²(5)=152.61, p<0.001) and difficulty level (χ²(4)=240.19, p<0.001) (**Fout! Verwijzingsbron niet gevonden.**A). However, after adjusting for difficulty level, squat duration remained shorter in all subsequent exposure periods compared to exposure period 1 (all p<0.001). These findings indicate that the reduction in squat duration was not solely attributable to progression to a more difficult exercise setting. A significant exposure period × difficulty interaction was also observed (χ²(15)=77.97, p<0.001). This interaction reflected greater reductions in squat duration at difficulty levels 2 to 5 than at level 1. Thus, changes in squat duration across exposure periods differed by difficulty level (**Fout! Verwijzingsbron niet gevonden.**B). Note that other rehabilitation exercises do, by virtue of their design, not have such apparent difficulty-level related effects on DMOs that may co-vary with the effects of period. All in all, this additional sensitivity analysis indicated that the reduction in squat duration over rehabilitation periods was maintained after adjusting for task difficulty, and that progression to more difficult tasks did not in itself explain the faster squats.

#### 3.2.3. Longitudinal individual changes

The abovementioned significant group-level improvements in squat durations, walking speed and step length coexisted with heterogeneous individual responses, with a good proportion of improvers (as expected given the group effect), but also a good proportion of non-responders and decliners (Figure 4). Despite group gains in several DMOs, underlying individual changes thus varied in direction and magnitude. This pattern is consistent with previous research reporting variability in mobility and DMOs in people with Parkinson’s disease (24–26). Similar variability in individual responses to rehabilitation exercises has also been reported in Parkinson’s disease (27). A direct precedent is the PRET-PD trial, in which individual changes in gait speed frequently exceeded the MDC in both directions despite overall group-level improvement (28). Thus, detectable declines in the present study should not be regarded as unexpected, but rather as evidence of individual response heterogeneity. Likewise, for DMOs without significant group-level effects (i.e., squat depth, pivot turning, and cadence), the majority of participants showed no detectable change, though smaller proportions exhibited clear improvements or declines. This MDC-based classification emphasizes that absence of group-level change does not imply unchanged mobility for every individual. MDC-based classification of improvers, decliners and non-responders thus complements group-level analyses by identifying individual changes that warrant clinical attention as they may have clinical importance. The latter is specifically the case for the DMOs gait speed and step length, for which interpretation of detectable change is strengthened by comparing our MDC thresholds to published Minimal Clinically Important Differences (MCIDs) thresholds in Parkinson’s disease: 0.082 m/s for gait speed and 0.036 m for step length (29) derived from standard clinical tests. Our MDC values for maximum gait speed and step length, derived during gamified AR exercises, exceeded these MCIDs. Acknowledging the different settings in which these MDCs and MCIDs were obtained, any individual change exceeding MDC was thus likely also clinically meaningful. Relatedly, given that our reported MDCs are greater than the MCIDs reported in literature (29), it may be that we have missed clinically important changes.

### 3.3 Strengths and limitations

A major strength of this study was the large volume of repeated longitudinal movement data obtained during routine rehabilitation. Across the six-week intervention, the analysis included tens of thousands of movement repetitions and segments across squatting, transfers, pivot turning, and straight walking domains. This repeated sampling allowed mobility to be characterized across multiple periods over the course of rehabilitation rather than from isolated clinical assessments typically taken before and after a rehabilitation intervention. The sample also included 78 participants with variation in disease severity, including different Hoehn and Yahr stages and MDS-UPDRS part III scores (Table 1), supporting the reliability and responsiveness of longitudinal mobility outcomes across a relatively heterogeneous population of people with Parkinson’s disease.

Another key strength was evaluating multi-domain mobility using lab-validated augmented-reality-derived DMOs (12). Crucially, DMOs were derived from routine rehabilitation sessions rather than through separate, supervised capacity tests. Demonstrating that (remote) rehabilitation technology can, alongside delivering rehabilitation interventions, also concurrently generate valid, reliable and responsive DMOs without an additional testing burden is particularly relevant for digital-health pathways. Finally, combining group-level effects with MDC-based individual effects lifts this body of work beyond a baseline reliability report. Instead, it demonstrated that DMOs can be used and interpreted longitudinally, not only at a group level but also at the level of the individual. This is particularly relevant given that patients with Parkinson’s disease and healthcare professionals have expressed interest in personalized monitoring to support understanding of disease progression, treatment effects and individual mobility-related problems (9). Integrating objective mobility outcomes into rehabilitation could help address these needs by providing repeated information on mobility performance that can complement conventional clinical assessments.

Some limitations should also be considered. First, limited contextual information was available for individual home rehabilitation sessions, which may have contributed to variability in DMOs. Contextual factors, such as changes in the home environment, physiotherapist instructions, chair height (specifically for transfers) (25), and distractions during rehabilitation exercises, were not systematically captured. Medication state was similarly unmonitored; dopaminergic medication can influence specific gait and turning parameters depending on task complexity and dual-task constraints(26). While the exercises recording averaging approach and the large volume of repeated observations to some extent mitigated the effect of these variations and the known omnipresent day-to-day fluctuations in this sample, environmental and contextual influences could not be eliminated. This limitation aligns with broader evidence that contextual factors contribute substantially to DMO variability in Parkinson’s disease (25). Whereas this variation can be seen as a limitation, it can at the same time be regarded a strength in that this study demonstrated the utility of DMOs in variable yet ecologically meaningful settings: a real-world clinical pathway.

Second, we acknowledge that performance during gamified augmented-reality rehabilitation exercises does not necessarily represent general daily-life mobility, as participants performed structured tasks with specific movement requirements guided by augmented-reality content and design features. The derived DMOs therefore characterize (changes in) performance in this specific context, constrained by the nature of the available dataset, rather than mobility across the full range of activities and contexts encountered in daily life.

### 3.4 Implications and future work

Previous work established the feasibility of deriving valid DMOs from position and orientation recordings of augmented-reality glasses during standardized clinical tests and gamified rehabilitation at home or in the lab (12, 30–35). Building on this foundation, the present findings demonstrate that such DMOs could be reliably and frequently parameterized over the course of a rehabilitation program without adding a separate assessment burden. This may help address an important limitation of current Parkinson’s disease management, where relatively infrequent clinical visits and reliance on subjective assessments can leave gaps in managing disease-related changes (36). Importantly, the suggested approach, where every rehabilitation exercise provides a valid and reliable DMO, would not replace supervised clinical capacity assessments. Instead, the DMOs complement supervised assessments by providing repeated, frequent, performance-based information on mobility during routine rehabilitation. The ability to obtain these measurements from routine rehabilitation sessions is key for a personalised digital-health approach as it can be integrated into existing (remote) rehabilitation clinical pathways rather than requiring an additional supervised assessments. The MDC further provides a simple framework for interpreting individual changes in mobility, which is essential for personalized rehabilitation. Future research should establish whether changes exceeding the MDC are clinically meaningful by linking MDC thresholds to clinical anchors and patient-reported outcomes, as illustrated by the available MCID thresholds for maximal gait speed and step length. This is important because the technical validity and reliability of digital outcomes do not necessarily establish their clinical meaningfulness, which remains insufficiently addressed in Parkinson’s disease trials (37). Establishing such thresholds for other mobility domains would enable more clinically relevant interpretation of individual changes.

For this approach to be translated into routine rehabilitation, further work is needed to develop robust automated processing and clinically interpretable visualization, while addressing usability and integration into existing clinical workflows. The next step is therefore not simply to collect more DMOs, but to determine how these DMOs can be presented and acted upon within clinical care. Such implementation could potentially support clinical feedback and decision-making by providing clinicians with objective information on patients’ mobility performance and quality. Such information goes beyond conventional rehabilitation exercise feedback scores, which are often quantitative counts or of gamified nature. Patient-facing feedback could similarly allow individuals to track the progress of their own mobility and support self-management (38). However, whether such information improves clinical decision-making or patient outcomes remains to be established prospectively.

The suggested approach where each rehabilitation exercise provides a valid and reliable DMO goes beyond Parkinson’s disease rehabilitation. There are opportunities to extend this approach to other neurological populations and (remote) rehabilitation pathways. For example, the ongoing DARE-STROKE cross-over randomized clinical trial is currently investigating the feasibility and effectiveness of a similar augmented-reality neurorehabilitation intervention in a group of 100 people in the sub-acute phase after stroke (39). The associated dataset, complemented by a lab-validation similar to van Doorn et al 2025 (12), would allow for deriving reliable and valid measures of mobility (transfers, turning, squatting and walking) but also for arm function (utilizing the hand tracking function of the AR device). Larger longitudinal datasets could subsequently support individualized modelling of mobility trajectories, utilizing meaningful individual thresholds such as the MDC to extend the scope beyond group effects towards personalized digitally-supported rehabilitation.

### 3.5 Conclusion

DMOs derived from augmented-reality data collected during a 6-week routine rehabilitation program demonstrated good-to-excellent reliability when DMOs are averaged over two consecutive rehabilitation exercises. DMO-specific MDC values provided thresholds for interpreting individual longitudinal changes. Over the course of rehabilitation, group-level improvements were observed in step length, maximal gait speed and squat duration. Individual-level responses were heterogeneous, with varying DMO-dependent proportions of participants showing changes exceeding the MDC. These findings demonstrate the potential of augmented-reality rehabilitation data to provide reliable and responsive mobility outcomes that are interpretable at both group and individual levels, complementing conventional clinical assessments without additional assessment burden, an important step towards personalized digitally supported rehabilitation.

## Data Availability

The minimal data set is available at Zenodo via 10.5281/zenodo.25320413

https://doi.org/10.5281/zenodo.25320413

## Supporting information

**S1 Table.** Strolll AR exercises.

**S2 Table.** Reliability, bias, and minimal-detectable change scores for different block (k=1,2 and 3) sizes with matching participants only.

**S3 Table**. Main effects of exposure period from linear mixed-effects analysis and reverse Helmert contrasts between exposure periods.

**S1 Video**. Examples of Strolll AR rehabilitation exercises.

## Notes

### Competing Interest Statement

Melvyn Roerdink (MR) works for one day per week as chief scientific officer with share options for Strolll Ltd., a digital therapeutics company developing augmented reality software for neurorehabilitation, in addition to his academic positions as Senior Scientist at Maastricht University (3 days per week) and Associate Professor Technology in Motion at Vrije Universiteit Amsterdam (1 day per week). These competing interests do not alter the authors' adherence to PLOS policies on sharing data and materials. The remaining authors declare that they have no competing interests.

### Author Declarations

Ethical approval was obtained from the accredited Medical Ethics Committee United, the Netherlands (R24.008, NL-005736). Participants signed their individual informed consent prior to participating in the study, in accordance with the Declaration of Helsinki.

